# Personalized interpretation of prostate-specific antigen to enhance prostate cancer screening

**DOI:** 10.64898/2026.12.02.26369501

**Authors:** Brody H Foy, Hongru Ni, Boya Guo, Harkirat Sohi, Cindy Zhang, Claire de la Calle, Colin C. Pritchard, Burcu F Darst, Keyan Salari

## Abstract

Prostate specific antigen (PSA) testing is a major component of prostate cancer (PC) screening. However, while elevated PSA is strongly associated with future PC risk, its interpretation is confounded by many other factors which influence PSA, such as age, prostate volume, and genetics. Despite this, PSA tests are often interpreted using generic population-based reference intervals (“population ranges”), which fail to reflect these inter-patient differences. We hypothesized that the use of personalized reference intervals (“personal ranges”), derived from each patient’s prior testing history, can be used to enhance PSA interpretation. Leveraging a novel Bayesian inference model, we constructed personal ranges for >100,000 patients from two large US health systems and the control arm of the landmark Prostate Cancer Prevention Trial. These PSA personal ranges accurately captured future PSA values in patients without PC. Deviation from the personal range was strongly associated with future PC risk, with similar risk magnitudes to that of standard PSA interpretations. However, the personal range captured a complementary aspect of risk to the population range. In both clinical cohorts, patients who presented with PSA outside both the population and personal range were over 150-fold more likely to develop clinically significant prostate cancer (Grade Group ≥2) than those inside both ranges (UW cohort: 0.1% v 11.4%, 161 [95% CI: 54-481]-fold increase, MGB cohort: 0.04% vs 6.7%, 182 [110-300]-fold increase). Our findings suggest that PSA personal ranges can be easily constructed from existing electronic health records, and that these ranges may enhance screening for prostate cancer, complementing the existing use of PSA population ranges.

## Introduction

Prostate specific antigen (PSA) testing is a core component of prostate cancer (PC) screening programs due to its low cost and ease of collection^1^. However, PSA testing alone can lack specificity for PC detection (particularly high-grade prostate cancers), increasing the risk of unnecessary biopsies and overdiagnosis of low-grade, indolent cancers^1–3^. While randomized clinical trials have reported that PSA PC screening reduces long-term prostate cancer mortality, the absolute reduction in deaths is small and correlates with increased detection of low-grade, localized cancers^4–8^. Given this, most guidelines have recommended PSA testing in the general population only with shared decision making between patient and clinician^9–13^, though the recent 2026 American Cancer Society guidelines instead support informed decision making for PSA screening in men aged 50-69.^13^

A key challenge for PSA-based screening is that the test can be influenced by many patient-specific factors, such as age, prostate volume, adiposity, and genetics^14–17^. As such, patients may maintain different PSA homeostasis when healthy. However, despite being stable, these inter-patient differences in PSA may still reflect long-term risk profiles. Patients with elevated baseline PSA (a patient’s first ever PSA value) have been shown to have higher risk of PC development and/or PC-related death, even for ostensibly normal values^18,19^. Studies have also shown that a genetic predisposition to higher PSA levels – measured via a PSA polygenic score – is associated with an increased rate of diagnostic evaluations, including prostate biopsies, rather than a true long-term PC risk of prostate cancer^14,15^.

PSA interpretation is further complicated by the fact that non-cancerous pathologies such as prostatitis, may cause temporary PSA elevations^20^. Prior analyses have shown that many PSA elevations often resolve within the years following the test, with one study reporting that 44% of patients presenting with PSA > 4ng/mL resolved to a normal value (<4ng/mL) within the following 4yrs^21^. Recent analysis of annual testing from a clinical trial showed similar findings, with >20% of PSA measurements above 2.5ng/mL falling below that threshold within this next year^22^. These results suggest that many PSA perturbations may be transient, leading to unnecessary biopsies and/or prostate cancer workups. To account for this, guidelines often recommend confirming new PSA elevations via repeat testing before further diagnostic evaluation^10^.

Despite these challenges, PSA values are still predominantly interpreted in the clinic using a generic population reference interval (‘normal range’), typically 0-4 ng/mL. This type of one-size-fits-all interval does not adequately account for inter-patient differences in PSA regulation^23^ and cannot distinguish between dynamic PSA elevations and stable but high PSA homeostasis. Within this context, we hypothesize that personalized PSA interpretation and thresholds^24^ may enhance diagnostic sensitivity for capturing high-grade, clinically significant prostate cancers and specificity for avoiding unnecessary biopsies.

Within recent work, we have shown how a patient’s prior clinical testing history can be used to construct personalized reference intervals (‘personal ranges’) for common laboratory tests^25,26^. Across a wide range of hematologic, metabolic, renal and inflammatory markers, deviations from these personal ranges were associated with future patient mortality, morbidities, and treatment outcomes^26^. Here, we apply this concept to a targeted analysis of PSA. Using our recently developed Bayesian inference model^26^, we constructed PSA personal ranges in >100,000 patients, using data from two major US health systems, as well as the placebo arm of a landmark prostate cancer clinical trial. We then systematically analyzed associations of PSA deviations from these personal ranges with risk of prostate cancer development.

## Methods

### Cohort definition

For this study, data from three large patient cohorts was retrospectively collected and analyzed. The first two cohorts comprise all patients with at least three recorded PSA tests within two major integrated health systems: the University of Washington Medicine (UWM) in Seattle, USA, and Mass General Brigham (MGB) in Boston, USA. For each cohort, all PSA test results were collected, alongside demographics, diagnostic histories, and pathology reports. Data was collected from UWM and MGB through querying of electronic health record databases. Gleason score and International Society of Urological Pathology (ISUP) Grade Group (GG) from prostate biopsies were extracted from patient pathology reports using regular expressions (at MGB) and using structured function calling^27^ with OpenAI’s GPT-5.2 language-model (at UWM run through a custom HIPAA compliant server). Accuracy of both approaches was validated through comparison of extractions to manual review of 100 cases with reported accuracy of 99% (99/100, UWM) and 95% (95/100, MGB).

Alongside the clinical cohorts, data was also collected from the placebo arm of the Prostate Cancer Prevention Trial (PCPT)^28,29^, a randomized clinical trial of finasteride use. For the PCPT cohort, all PSA testing (whether performed in study or clinically) was recorded, alongside all positive prostate biopsy results. Additionally, most PCPT participants underwent a non-clinically indicated prostate biopsy at the study endpoint (approximately 7 yrs post enrolment), providing an unbiased estimate of prostate cancer prevalence. In this study, patients from PCPT were excluded if they did not have at least 3 PSA measurements or did not undergo an end-of-study biopsy. The PCPT study protocol also excluded patients whose first PSA test was >3 ng/mL. No equivalent exclusion was placed on the clinical cohorts, to allow for risk analysis in patients with predisposition to high PSA.

For biopsies in all three cohorts, the highest recorded Gleason score across all cores was taken as the primary outcome. Scores were mapped to ISUP GG as: 3+3: GG1; 3+4: GG2; 4+3: GG3; 4+4, 3+5, and 5+3: GG4; 4+5, 5+4, and 5+5: GG5. Biopsies without a Gleason score and/or Gleason scores below 3+3 were considered negative. To reduce the influence of non-clinically significant cancers, the primary outcome was a positive biopsy with ≥GG2.

### Estimation of personalized reference intervals for PSA

PSA personalized reference intervals (‘personal ranges’) were estimated using a prior published Bayesian inference model^26^. In short, this model assumes that a patient’s PSA level is regulated around a personalized setpoint, with individualized, normally distributed variance. As a prior distribution, we assumed this PSA Setpoint was uniformly distributed between 0-20 ng/mL, with variance uniformly distributed between 0-1 ng/mL: an estimate of average inter-patient PSA variance in the UWM cohort. Using these priors, PSA ranges were iteratively calculated via Bayes theorem, using each patient’s first three isolated outpatient PSA tests. Isolated refers to tests that were >90 days apart from other PSA testing; a restriction chosen to exclude non-stable testing (e.g., frequent testing during short-term illness, or repeat testing after an analytical error, etc.). Patients from all three cohorts were excluded if they were diagnosed with prostate cancer (UWM, PCPT: of at least the outcome grade group; MGB: of any grade group) prior to their third isolated PSA test. To assess sensitivity to this exclusion, key UWM results were successfully replicated using the more severe exclusion criteria from the MGB cohort (**Supp. Fig. 1**). To avoid influence of extreme PSA values (e.g., due to prostatitis, etc.), isolated PSA values above 20 were excluded from personal range estimation. Patients with PSA values below the reporting limit (i.e., <0.03ng/mL) during personal range estimation were excluded from the UWM cohort, due to this typically reflecting cases with prostate cancer, prior prostatectomy or androgen therapy. In the MGB cohort, these values were instead replaced by 0.015 (n=110/111,236 patients), which led to extremely similar findings to in the UWM cohort, suggesting this was not a source of significant confounding. Given PSA values are exponentially distributed, PSA personal ranges were fit after log transformation [log(PSA+0.01)], but this produced worse fits to future patient values than the normal distribution approach.

Accuracy of the PSA personal ranges was measured in the UWM cohort against their ability to predict future isolated PSA test results in patients who never developed prostate cancer. Setpoint accuracy was measured using median absolute error, and personal range calibration was measured using the Kolmogorov-Smirnov (KS) deviation statistic. To ensure calibration was not biased by cancel-out errors (i.e., where under-calibration in one patient can be cancelled out by over-calibration in another patient, artificially reducing total calibration error), calibration error was calculated separately for each quintile of PSA results. For comparison, we also measured median and calibration error when using the population range as a personal range (considering the setpoint as the mid-point of the range), and when constructing a personal range using: Baseline PSA ± 1.96 SDs. For the Baseline range, SD was derived from the average intra-patient coefficient of variation of 6.8% for PSA, in the European Federation of Laboratory Medicine’s biological variation database^30^. This Baseline model reflects a small degree of personalization: centering a range on a patient’s first PSA result, but assuming that all patients have the same degree of PSA variation.

### Prostate cancer associations

The association of PSA with prostate cancer was estimated for four primary metrics: Baseline PSA: A patient’s first isolated test result; PSA Setpoint: the center point of the personal range; Presenting PSA: an outpatient PSA measured after personal range calculation; and PSA Delta: the difference between Presenting PSA and the PSA Setpoint. For each metric, PC associations were measured at varied time periods after personal range calculation: 0-1y, 1-2y, 2-3y, 3-4y, 4-5y, >5y. For each time period, the first PSA during the window was taken as the Presenting PSA. The primary outcome was biopsy-confirmed ≥GG2 prostate cancer, with additional analyses performed using other GG thresholds. For each analysis, patients were excluded if they were diagnosed with PC at the same or higher grade prior to their Presenting PSA collection time. MGB patients were more restrictively censored at the time of their first PC-positive biopsy, regardless of grade group. Key UWM findings were successfully replicated after applying this more severe exclusion criteria (**Supp. Fig. 1**). Associations between metrics and PC were measured over fixed time periods via logistic regression and using time-to-event analysis via Cox proportional-hazard modelling and Kaplan-Meier analysis. Univariable associations were measured, as well as associations after adjustment for age at Presenting PSA (UWM, PCPT) or setpoint (MGB) and race. Associations in the MGB cohort were additionally adjusted for the nearest BMI within 2yrs of the Presenting PSA.

Race was quantized using one-hot encoding into binary variables for White, Black/African American, Asian, Other, and Unknown/Missing. In the MGB cohort, the Other grouping was additional broken out into separate groups for American Indian/Alaska Native, Native Hawaiian/Pacific Islander, and Two or more. To assess clinical efficacy of biopsy decisions, PCPT analyses were performed considering all biopsies, and only considering clinical biopsies (i.e., ignoring results of end-of-study biopsies). For all time-to-event analyses, patients were censored at the date of their last PSA test. For fixed time analyses (i.e., cancer within 1yr, etc.), patients without a diagnosis at the outcome grade within that period were excluded if they did not have a PSA test or later diagnosis at least 1yr after their Presenting PSA; a diagnosis below the outcome grade within the period was counted as negative.

### Estimation of true PC burden

In the two clinical cohorts, most patients did not receive a prostate biopsy within a year of a given Presenting PSA, leading to an underestimate of true PC prevalence. In most analyses in this study, we assume a lack of biopsy indicates a negative finding. However, to account for this potential underdiagnosis confounding, we also estimate the total PC burden over 1yr, using Bayesian probability theory. We first define:

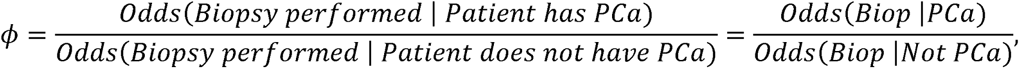

as the clinical effectiveness: i.e., how effectively biopsies are targeted to patients with underlying PC. We expand the numerator and denominator, and apply basic probability theory rules to give:

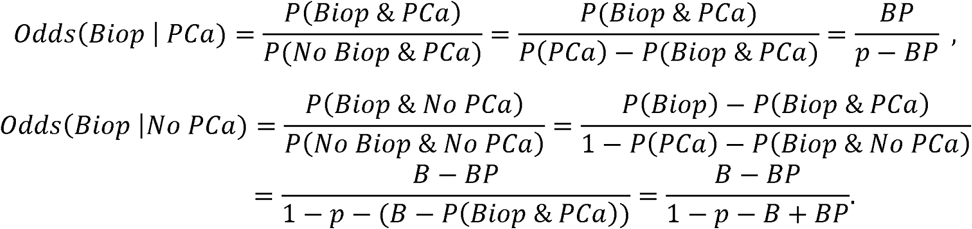

Combining these gives:

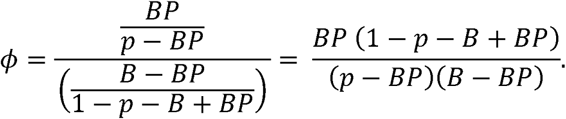

Rearranging and simplifying down, we have that:

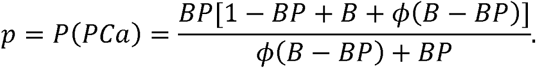

For any given group, BP is the observed 1yr PC diagnosis rate (*P(Biop* & *PCa*)), and B is the observed biopsy rate (P(Biop)), meaning the true PC rate can be estimated under varied assumptions of clinical biopsy effectiveness (*ϕ*). Using end-of-study biopsies in the PCPT cohort, *ϕ* can be directly estimated as 5.5. Given we are interested in PC over 1yr (instead of at end-of-study), and that the MGB and UWM cohorts may have different effectiveness rates, we conservatively assume a feasible range of 2-10 for *ϕ*.

Using this range, we estimated true PC burden in the MGB and UWM cohorts, stratified by whether a patient’s presenting PSA was within the population and/or personal ranges. We then calculated the sensitivity, specificity, positive and negative predictive value, and number needed to biopsy per PC detection, using these undiagnosed PC estimates. These metrics were estimated for standard clinical practice, as well as for two hypothetic biopsy strategies: a restrictive strategy where no patients in a group (e.g., inside the PSA population range, etc.) were ever biopsied, and an expansive strategy where all patients in a group (e.g., outside the PSA personal range, etc.) were biopsied.

### Statistical analysis

Statistical differences between groups were measured using two-sided t-tests for sample means and chi-squared tests for event rates. Differences between time-to-event rates were estimated using a logrank test. A standard significance threshold of p<0.05 was used unless otherwise specified. All analyses were performed in Python 3.12 (UWM), R 4.5.3 (MGB), and R 4.4.1 (PCPT).

## Results

Summary characteristics of the three cohorts are given in **Table 1**. **Fig. 1a** shows representative PSA trajectories from four patients in the UWM cohort, reflecting different PC trajectories, which we hypothesize have different risk profiles. One patient’s trajectory (top left) is longitudinally stable (inside their personal range) and normal (inside the population range) reflecting low risk. One patient is stable but abnormal (bottom left); reflecting moderate risk, and being more likely to undergo biopsy. One patient is unstable but initially normal (top right), exiting their personal range a year before they exit the population range; reflecting moderately high risk, and potentially having delayed PC diagnosis. The final patient is both unstable and abnormal (bottom right), exiting both ranges simultaneously, and reflecting high risk.

**Figure 1.**
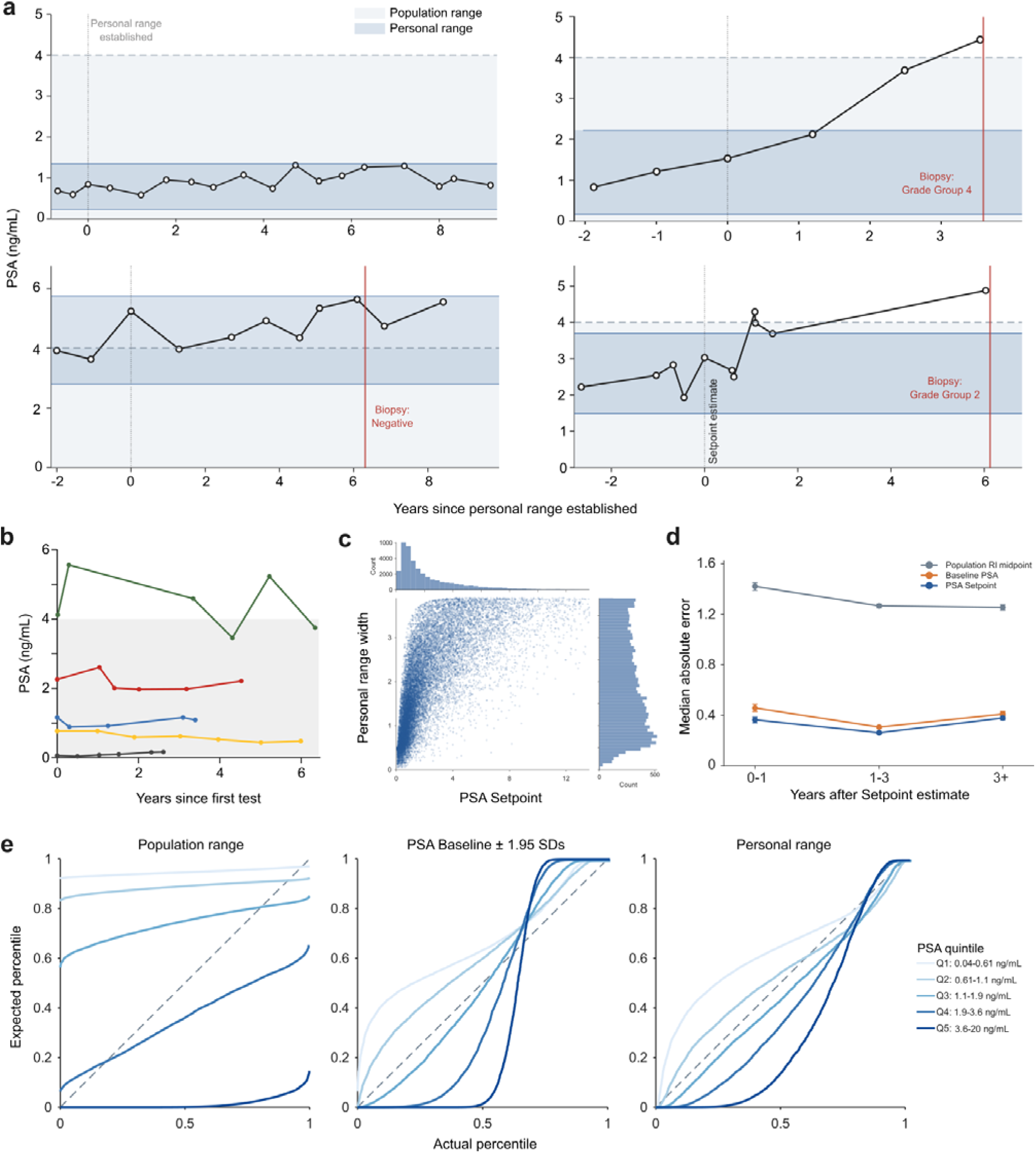
Physiologic viability of personalized PSA reference intervals in UWM. **a,** Longitudinal PSA trajectories in four UWM patients, showing examples of staying inside both the population and personal range, inside one range but outside the other, or outside both. **b,** Stable longitudinal PSA trajectories for 5 UWM patients with large differences in homeostatic setpoint, and individual variability. **c,** Estimated setpoint values and personal range widths in UWM patients without prostate cancer. **d,** Median absolute error when using the population range, Baseline PSA, and the PSA Setpoint as a predictor for future PSA values. **e,** Calibration of the population range, an average-width Baseline PSA range, and the personalized range, against a theoretical normal distribution, across PSA quintiles. Error bars in **d** reflect a 95% confidence interval on the median absolute error. The standard deviation used for Baseline PSA in **e,** is the average intra-patient variance for PSA reported in the European Federation of Laboratory Medicine’s biological variation database^30^.

**Table 1.** Cohort characteristics.

| **Characteristic** | **UWM** | **MGB** | **PCPT** |
|---|---|---|---|
| N | 17,920 | 111,236 | 5,692 |
| Age at setpoint, y, median [IQR] | 64.4 [58.0-70.3] | 57.6 [52.6-64.9] | 64.9 [60.8-68.9] |
| **Race, n (%)** |  |  |  |
| White | 12,579 (70.2%) | 94,465 (84.9%) | 5,428 (95.5%) |
| Black | 747 (4.2%) | 5,690 (5.1%) | 184 (3.2%) |
| Other | 2,380 (13.3%) | 4,035 (3.6%) | 71 (1.2%) |
| Unknown or missing | 2,214 (12.4%) | 7,046 (6.3%) | 0 (0.0%) |
| **PSA distributions** |  |  |  |
| Baseline PSA, ng/mL, median [IQR] | 1.27 [0.65-3.08] | 0.90 [0.57-1.55] | 1.10 [0.70-1.80] |
| Setpoint PSA, ng/mL, median [IQR] | 1.38 [0.71-3.14] | 0.98 [0.61-1.72] | 1.17 [0.71-1.90] |
| **Outcome** |  |  |  |
| PC ≥GG1, n (%) | 1,306 (7.3%) | 10,311 (9.3%) | 871 (15.3%) |
| PC ≥GG2, n (%) | 960 (5.4%) | 5,576 (5.0%) | 194 (3.4%) |
| PC ≥GG3, n (%) | 360 (2.0%) | 2,655 (2.4%) | 61 (1.1%) |
| PC ≥GG4, n (%) | 143 (0.8%) | 1,681 (1.5%) | 32 (0.6%) |

*Data is reported as median [IQR] unless otherwise noted. Setpoints were calculated at the third isolated outpatient PSA test. Prostate cancer refers to any biopsy-confirmed diagnosis of Grade Group ≥2 prostate cancer, at any time after setpoint calculation.*

### PSA has individualized regulation that is well captured by personal ranges

**Fig. 1b** shows representative PSA trajectories of 5 UWM patients who did not develop PC. These trajectories show clear evidence that different patients maintain different PSA setpoints, and have different degrees of PSA variation. The population range (0-4 ng/mL) does not capture these individual patient factors well, reflecting a substantial over-estimate of normal individual variance. Using our Bayesian inference method^26^, we instead constructed PSA personal ranges for all patients, based on their first 3 isolated outpatient PSA tests (**Fig. 1c**). While increased setpoints were associated with higher variation (i.e., wider personal ranges), many patients still exhibited stable PSA homeostasis, while maintaining setpoints outside the population range (**Fig. 1c**). Compared to the population range midpoint and Baseline PSA, the PSA Setpoint more accurately predicted future PSA values in patients without PC, over both short and long timeframes (**Fig. 1d**). Similarly, the Bayesian personal range showed better calibration error in capturing future values than either the population range or a Baseline PSA-based personal range (**Fig. 1e**). This suggests that these Bayesian personal ranges can be accurately constructed from only limited PSA test data.

### PSA Setpoint deviations are strongly associated with future PC risk

In **Fig. 2a-b** we provide exclusion criteria for the three study cohorts, alongside a study design schematic and definitions of the four primary study metrics: Baseline PSA, PSA Setpoint, Presenting PSA, and PSA Delta (the deviation from PSA Setpoint). Across all three cohorts, all four metrics show strong associations with PC risk, over both short and long timeframes (**Fig. 2c**). In the MGB and PCPT cohorts, PSA Delta shows a broadly equivalent risk signature to the Presenting PSA, while in the UWM cohort its risk signal was moderately lower (**Fig. 2c**). The risk signatures for each metric were also consistent across the range of Grade Groups (**Supp. Fig. 2**).

**Figure 2.**
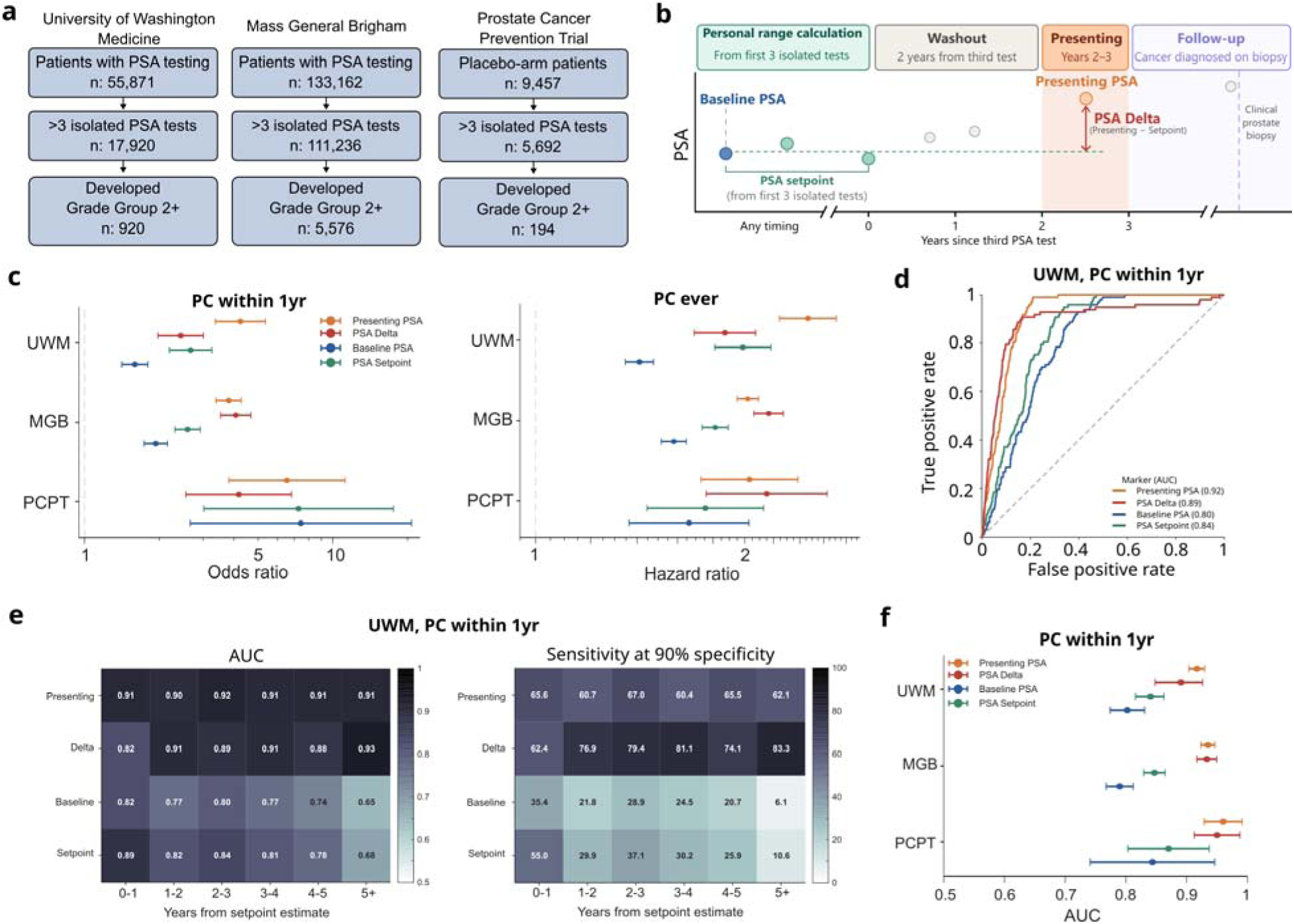
Performance of PSA metrics as univariable predictors of future prostate cancer. **a,** Exclusion diagrams of the three study cohorts. **b,** Definition and study design for the four primary metrics: Baseline PSA, PSA Setpoint, Presenting PSA, and PSA Delta. **c,** Odds ratios, and hazard ratios for future prostate cancer diagnosis for the four metrics. d, Area-under the receiver-operating characteristic (AUC) values for predicting future PSA, at UWM. **e,** AUC values and sensitivity at 90% specificity for the four metrics across varying lengths of time since setpoint estimation. f, Summary of AUC values for predicting future prostate cancer, across the three cohorts. Odds ratios and hazard ratios in c are adjusted for age and race; MGB results are additionally adjusted for BMI. Results in **c, d,** and f are calculated using presenting values 2-3yrs post setpoint estimation. Prostate cancer refers to biopsy-confirmed Grade Group ≥2. Results for other grade groups are given in **Supp. Fig 2-3**. Given the long right-tail of PSA values, odds and hazard ratios in panel c were calculated after log2 transformation (for PSA Delta this was log2(Presenting PSA) – log2(Setpoint), to avoid infinite blow-up issues). Ratios without this transformation are presented in **Supp. Fig. 6**. Exact values for odds and hazard ratios over different washout periods and grade groups are given in **Supp. Table 1-6**.

When considered as univariable predictors, PSA Delta and Presenting PSA had similar area-under receiver-operating curve (AUC) values in the UWM cohort, which were larger than those for Baseline PSA and the PSA Setpoint (**Fig. 2d**). While PSA Delta and Presenting PSA achieved similar AUCs for PC prediction, PSA Delta was better calibrated to sensitive predictions, achieving higher sensitivity at a fixed 90% specificity than Presenting PSA (**Fig. 2e**). The finding of comparative AUC values between PSA Delta and Presenting PSA, was replicated in the MGB and PCPT cohorts (**Fig. 2f**) and was stable across grade groups (**Supp. Fig. 3**). Collectively, this suggests that PSA deviations from a patient’s homeostatic baseline (i.e., the PSA Delta) are broadly as predictive of future PC as a patient’s presenting PSA value.

### PSA population and personal range deviations provide complementary risk signatures

Given the strong associations of both PSA Delta and Presenting PSA with future prostate cancer development, we sought to investigate their value in a multivariable setting, using both population and personal ranges (the binary analogies of Presenting PSA and PSA Delta). Using the Presenting PSA from 2-3yrs post setpoint estimation, patients were classified into four groups based on whether this PSA was inside or outside the population and/or personal range. Across all three cohorts, we consistently found that population and personal range deviations were complementary and additive, with the highest risk patients being those who presented with PSA values simultaneously outside both ranges (**Fig. 3a-b**). This was true in both time-to-event analyses (**Fig. 3a**) as well as over fixed time periods (**Fig. 3b**). In the two clinical cohorts, patients with PSA values outside both ranges exhibited over 100-fold risk increases in 1yr PC rates, compared to patients inside both ranges (UWM: 11.2% v 0.1%, MGB: 6.7% v 0.04%), with 5-fold risk increase observed in PCPT (13.8% v 2.6%) (**Fig. 3b**). The complementary nature of these risk signatures was seen across all grade groups (**Supp Fig. 4**), as well as separately across patient age groups (**Supp. Fig. 5**).

**Figure 3.**
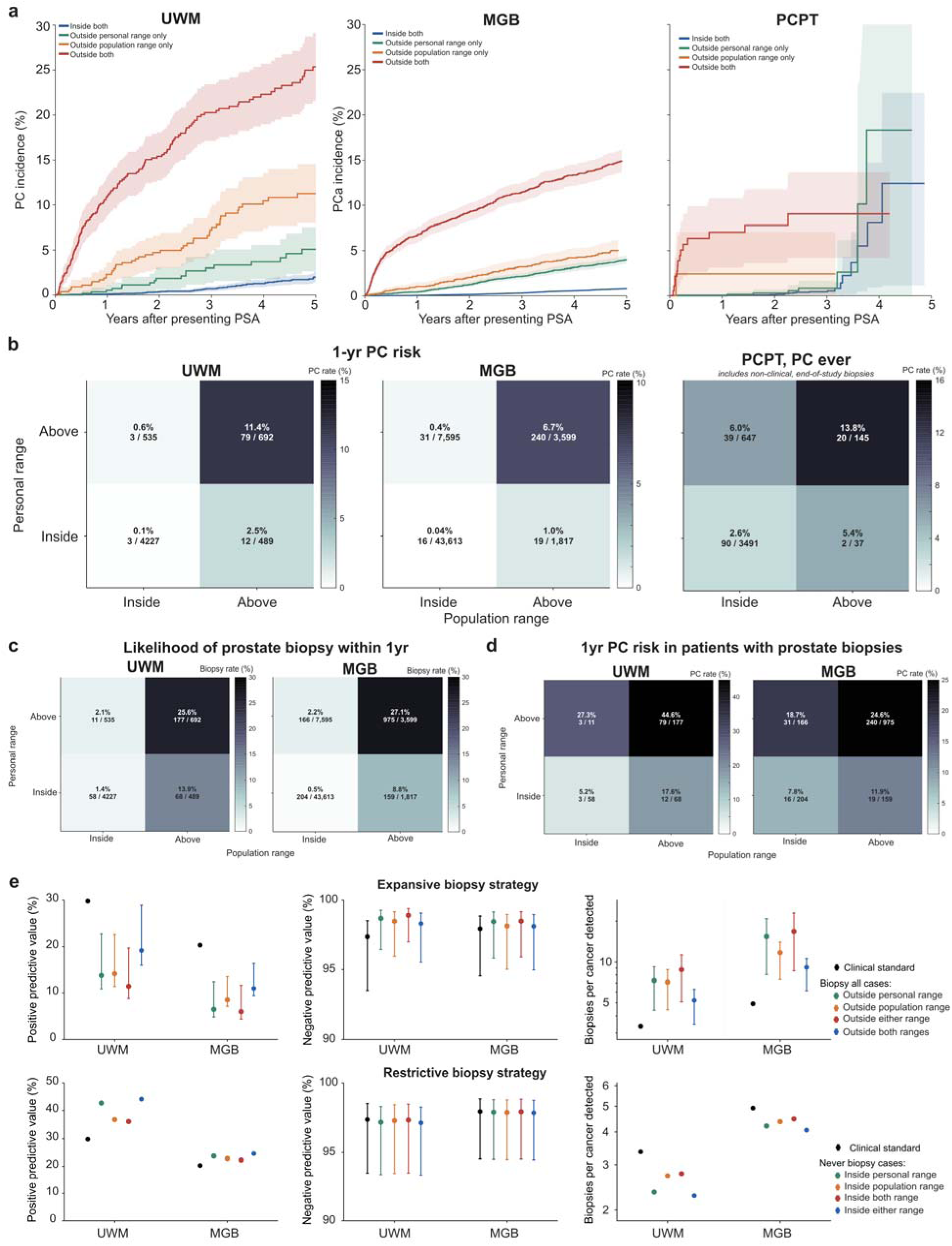
Value of PSA population and personal ranges for prostate cancer biopsy decisions. **a,** Prostate cancer incidence over time, stratified by whether the presenting PSA is inside or outside the population and/or personal ranges. **b,** 1yr (UWM, MGB), and end-of-study (PCPT) prostate cancer risk stratified by presenting PSA group. **c-d,** Likelihood a biopsy is performed (c), and biopsy findings (d), stratified by presenting PSA group. **e,** Estimated positive and negative predictive value, and biopsies performed per cancer detected, if population and/or personal ranges were used alongside current clinical practice to inform biopsy decisions, in either expansive or restrictive ways. Results in all panels use Presenting PSA values 2-3yrs post setpoint estimation, unless otherwise noted. PC refers to biopsy-confirmed Grade Group ≥2 cancer. Results for other cancer grade groups are given in **Supp. Fig. 4**, and results stratified by age are given in **Supp. Fig. 5**. Error bars in **e,** reflect varied assumptions of how much more frequently patients with PC are biopsied than patients without, based on non-PSA factors (lower-bound: 2x more, upper-bound: 10x more, point-estimate: 5.5x more, see **methods** for further details). For the personal range, only deviations above the range upper limit were considered as a potential PC signal.

### Personal range risk signatures may be underestimated due to biopsy confounding

In **Fig. 3a-b**, we observed that patients who were only outside the population range had higher PC risk than those who were only outside the personal range. However, this may be confounded by the fact that PSA population ranges are actively used in clinical practice to inform biopsy decisions, whereas personal ranges are not. We see clear evidence of this confounding in the two clinical cohorts, with patients being 4-6-fold more likely to undergo a biopsy when their PSA is only outside the population range than when it is only outside the personal range (UWM: 13.9% v 2.3%, MGB: 8.8% v 2.2%) (**Fig. 3c**). When limited to patients who underwent a prostate biopsy within 1yr of their Presenting PSA, we find that isolated deviation from the personal range is 1.3-1.6-fold more predictive of PC risk than isolated deviation from the population range (UWM: 23.1% v 17.6%, MGB: 18.6% v 11.9%) (**Fig. 3d**). Supporting this, long-term rates of PC diagnosis in the PCPT cohort (who underwent non-clinical, end-of-study biopsies) were higher for patients only outside the personal range than those only outside the population range (6.0% v 5.4%), though this difference was not statistically significant (**Fig. 3b**).

Over varied assumptions of the clinical effectiveness of biopsy decisions (see Methods), we estimated the positive and negative predictive values, and number-needed-to-biopsy per PC detection, for population and/or personal range-based biopsy strategies (**Fig. 3e**). Under simulations of both expansive (where all patients outside a range are biopsied) and restrictive (where patients inside a range are never biopsied) strategies, joint use of both ranges generated the best performance, with higher positive and negative predictive values, and lower numbers-needed-to-biopsy across both UWM and MGB cohorts (**Fig. 3e**). Notably, incorporating both ranges maintains similarly high NPV as current clinical standards, particularly relevant given longstanding efforts to reduce unnecessary PSA screening^5^. This suggests that PSA personal ranges could be integrated with existing population ranges, to both identify patients who may benefit from biopsy, or conversely, to rule out potentially unnecessary biopsies.

## Discussion

In this large, multi-center study, we showed how a patient’s prior PSA testing history can be used to construct personal PSA ranges. In univariable analysis, PSA deviations from a patient’s setpoint were strongly associated with PC development. Joint analysis of population and personal ranges showed that each range captured a complementary aspect of risk, with the highest risk patients being those who simultaneously deviated from both ranges. Results were successfully validated across multiple geographically diverse, independent cohorts, were consistent across Grade Group and patient age (**Supp. Fig. 2-5**), and robust to analytical and data exclusion choices (**Supp. Fig. 1, 6**). These results suggest that personalized PSA interpretation may be able to enhance PC screening efficacy in a way that complements existing approaches.

The insufficiency of population ranges for interpreting tests with individualized regulation has been well established for decades^24–26,31^. However, personal ranges are rarely used in practice due to a lack of clear implementation pathways, with historical approaches relying on non-clinical prospective collection studies^31^. Our current work establishes that PSA setpoints and personal ranges can be readily estimated from a patient’s prior clinical testing history without requiring prospective collection. We additionally note that the PSA Setpoint and Baseline PSA are strongly correlated, so while the PSA setpoint better captures future values (as seen in **Fig. 1**), much of the clinical benefit of personal ranges could likely be obtained by simply considering deviation from PSA Baseline. The individualized nature of PSA regulation has been already established by other groups, with tools such as PSA polygenic scores showing strong PC association with benign PSA variation rather than PC^14,15^. The personal ranges in this study indirectly capture part of these genetic factors using lower-cost testing, while also accounting for non-genetic influences on regulation, such as age and prostate volume^14–17^. A clear avenue for future work would involve the integration of polygenic scores alongside personal ranges to better separate genetic and non-genetic influences on PSA regulation.

The idea of tracking PSA deviations is broadly coherent with existing ideas in PC research, such as PSA velocity or doubling time, which have been proposed as metrics for PC detection and post-treatment monitoring^32,33^. These methods typically consider PSA changes over weeks or months, often limited to testing within the past year, to best estimate rate of change and current disease activity^34^. However, unlike these metrics, the personal range deviation is independent of the timeframe of the deviation. Instead, it provides a signal as to when PSA values have meaningfully exceeded historic norms for a given patient. Given this, compared to PSA velocity or doubling time, the personal range may be of particular relevance for use in pre-cancer, outpatient settings, where patients may go multiple years between PSA tests and these alternative metrics may be difficult to calculate reliably.

Our most significant finding is that PSA population and personal ranges capture complementary aspects of risk, with >100-fold 1yr PC risk for patients outside both intervals compared to patients inside both (UWM: 0.1% vs 11.4%, MGB: 0.04% vs 6.7%). It has been well established that the absolute value of PSA is strongly associated with PC risk, whether at baseline^18,19^ or in routine screening^9,10,22^. Similarly, analysis of metrics such as PSA velocity has established that dynamic changes in PSA may also be predictive of outcomes^32,33^. Building upon this existing work, our results show that the risk induced by stable elevations in PSA (i.e., Baseline PSA) and by dynamic increases in PSA (i.e., PSA Delta) are at least partially separate and/or additive (**Fig. 3**) This aligns with recent work by our group, showing similar effects for other routine laboratory markers^25,26^, and suggests that personal ranges should not be seen as alternatives to population ranges, but rather as complementary tools.

Importantly, personal range deviations showed strong PC risk signals even in the presence of significant confounding from biopsy practices. While clinicians may qualitatively consider a patient’s PSA trajectory, there is currently no widespread quantitative framework for evaluating these personalized PSA deviations. Conversely, PSA values are routinely flagged in electronic health record systems if they are above the population range (e.g., > 4 ng/mL). This clearly has an influence on clinical biopsy decisions, with **Fig. 3** showing that patients outside the personal range undergo biopsies at far lower rates than those outside the population range. After controlling for this effect, personal range deviations showed similar or potentially stronger risk signals than population range deviations. This suggests that many results in **Fig. 2-3** may reflect underestimates of personal range and/or PSA Delta associations with disease, given biopsy confounding.

Our results provide evidence that personalized PSA interpretation may be able to enhance PC screening. However, while this study is multi-center, it is still reliant on retrospective analysis, with clear need to confirm results prospectively. Similarly, given the use of longitudinal data, this study does not incorporate analysis of more modern prostate biopsy decision guidance tools, such as magnetic resonance imaging or secondary biomarkers^35–37^. A clear avenue for future work is the analysis of PSA personal ranges alongside other biopsy guidance tools, as well as analysis in the context of post-cancer diagnosis decision making (e.g., tailoring intensity of active surveillance, etc.). We also note that while our study incorporated three distinct cohorts, there is still need to confirm findings in more ethnically diverse populations.

## Conclusion

In summary, our results show that PSA personal ranges can be readily constructed from existing patient testing histories and accurately capture future healthy PSA values. Use of these personal ranges alongside established population normal ranges greatly enhanced diagnostic sensitivity for clinically significant PC. Results were confirmed across two large, independent US health systems (UWM and MGB) and in the control arm of a randomized clinical trial (PCPT). These findings suggest that personalized PSA reference intervals may be able to enhance PC detection and care.

## Ethics

This study was performed under a waiver of informed consent due to minimal risk. The research protocol for University of Washington Medicine data was approved by the University of Washington Medicine Institutional Review Board. The research protocol for Mass General Brigham data was approved by the Mass General Brigham Institutional Review Board. The research protocol for the PCPT data was approved by the Fred Hutchinson Cancer Center Institutional Review Board, and all participants provided informed written consent.

## Code availability

Code for calculating personalized perRI reference intervals using the Bayesian framework is available at https://github.com/cnmnzhang/.

## Data availability

Due to limitations on sharing of protected health information, individual patient data cannot be shared.

## Author contributions

BHF, CCP, BFD, and KS conceived of the study. BHF, HN, and BG performed primary data analysis, with supporting analysis from HS and CZ. CL, CCP, and KS provided clinical input. All authors contributed to data interpretation and manuscript writing.

