## Supplementary File 1 for "Personalized interpretation of prostate-specific antigen to enhance prostate cancer screening"

Brody H Foy^1,2,3,^*^,ⱡ^, Hongru Ni^4,^*, Boya Guo^5^, Harkirat Sohi^1^, Cindy Zhang^1,6^, Claire de la Calle^7^, Colin C. Pritchard^1,3^, Burcu F Darst^5^, Keyan Salari^4,8,9,ⱡ^

^1^Department of Laboratory Medicine & Pathology, University of Washington, Seattle, WA
^2^Department of Bioengineering, University of Washington, Seattle, WA
^3^Brotman Baty Institute for Precision Medicine, Seattle, WA
^4^Department of Urology, Mass General Brigham, Boston, MA
^5^Public Health Sciences Division, Fred Hutchison Cancer Center, Seattle, WA
^6^Department of Biomedical Informatics and Medical Education, University of Washington, Seattle, WA
^7^Department of Urology, University of Washington, Seattle, WA

^8^Center for Genomic Medicine, Massachusetts General Hospital, Boston, MA
^9^Broad Institute, Cambridge, MA

*These authors contributed equally

^ⱡ^Correspondence to Brody H Foy ([brodyfoy@uw.edu](mailto:brodyfoy@uw.edu), University of Washington Medicine), and Keyan Salari ([ksalari@mgh.harvard.edu](mailto:ksalari@mgh.harvard.edu), Mass General Brigham).

**Contents:**

- Supplementary Figures 1-6

Note: **Supplementary Tables** are presented in **Supplementary File 2**

Supplementary Figures

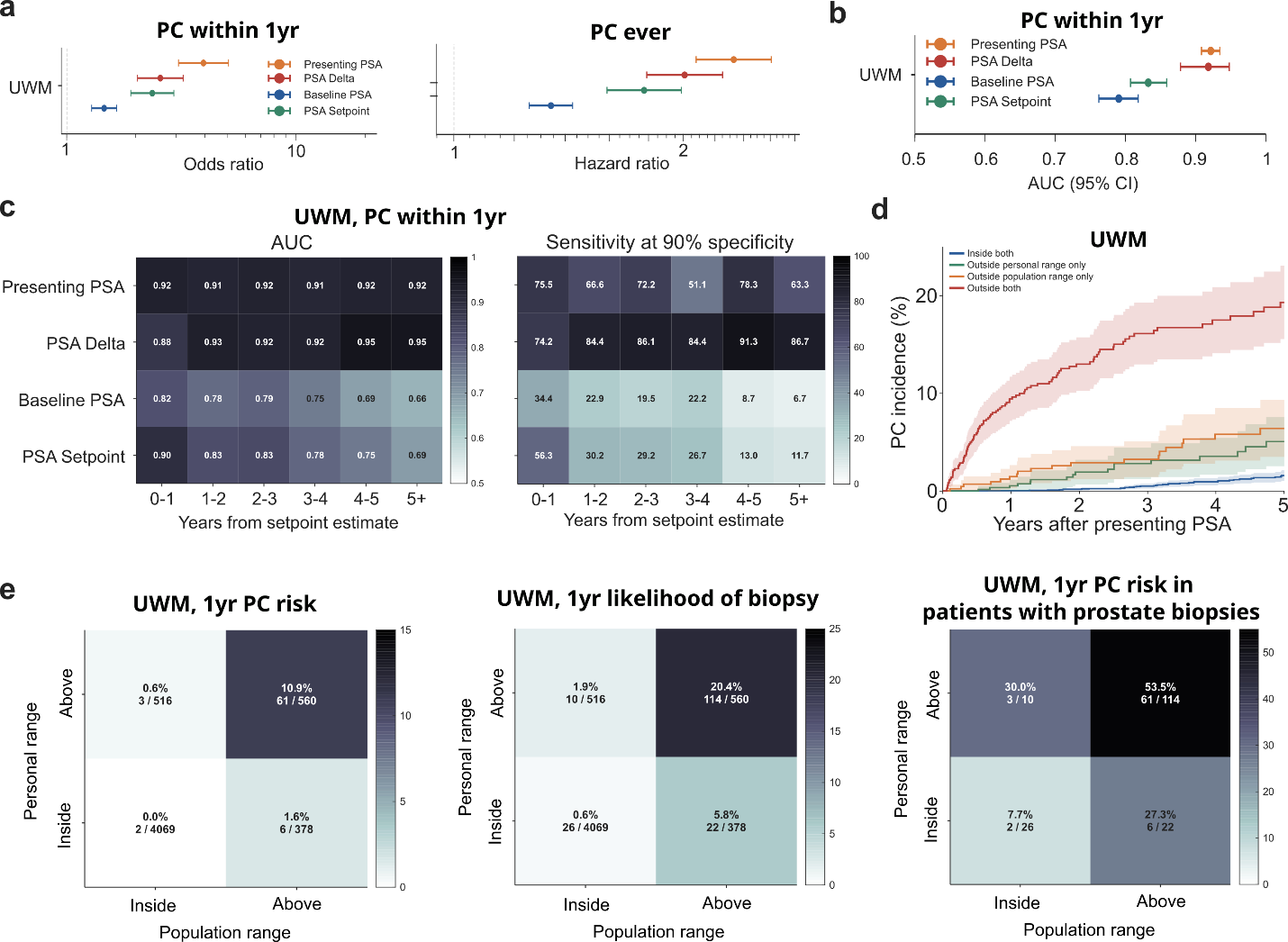

**Supplementary Figure 1 | Recreation of UWM results under more restrictive censoring.** Key results from **Figure 2-3** are recreated in the UWM cohort after censoring each patient at the time of first PC diagnosis, regardless of grade; instead of censoring only at the time of PC diagnosis at the given grade group or higher. **a,** Odds and hazard ratios for each metric for PC development at Grade Group 2 or higher. **b,** AUC values for each metric for PC within 1yr. **c**, AUC values and sensitivity at 90% specificity for PC diagnosis within 1yr, over varied washout periods. **d,** Kaplan-Meier curves for PC incidence stratified by whether a patient’s Presenting PSA was inside or outside the personal and/or population ranges. **e,** 1yr PC risk, likelihood of biopsy, and PC risk conditional on having a biopsy, in the UWM cohort, stratified by whether a patient’s Presenting PSA was inside or outside the personal and/or population ranges. Results across all panels refer to PC diagnosis of Grade Group 2 or higher. Results in **a, b, d,** and **e** were calculated using a Presenting PSA from 2-3yrs post setpoint estimation. Signals across these panels are highly consistent with results in **Figure 2-3**, suggesting findings are robust to the severity of the censoring strategy.

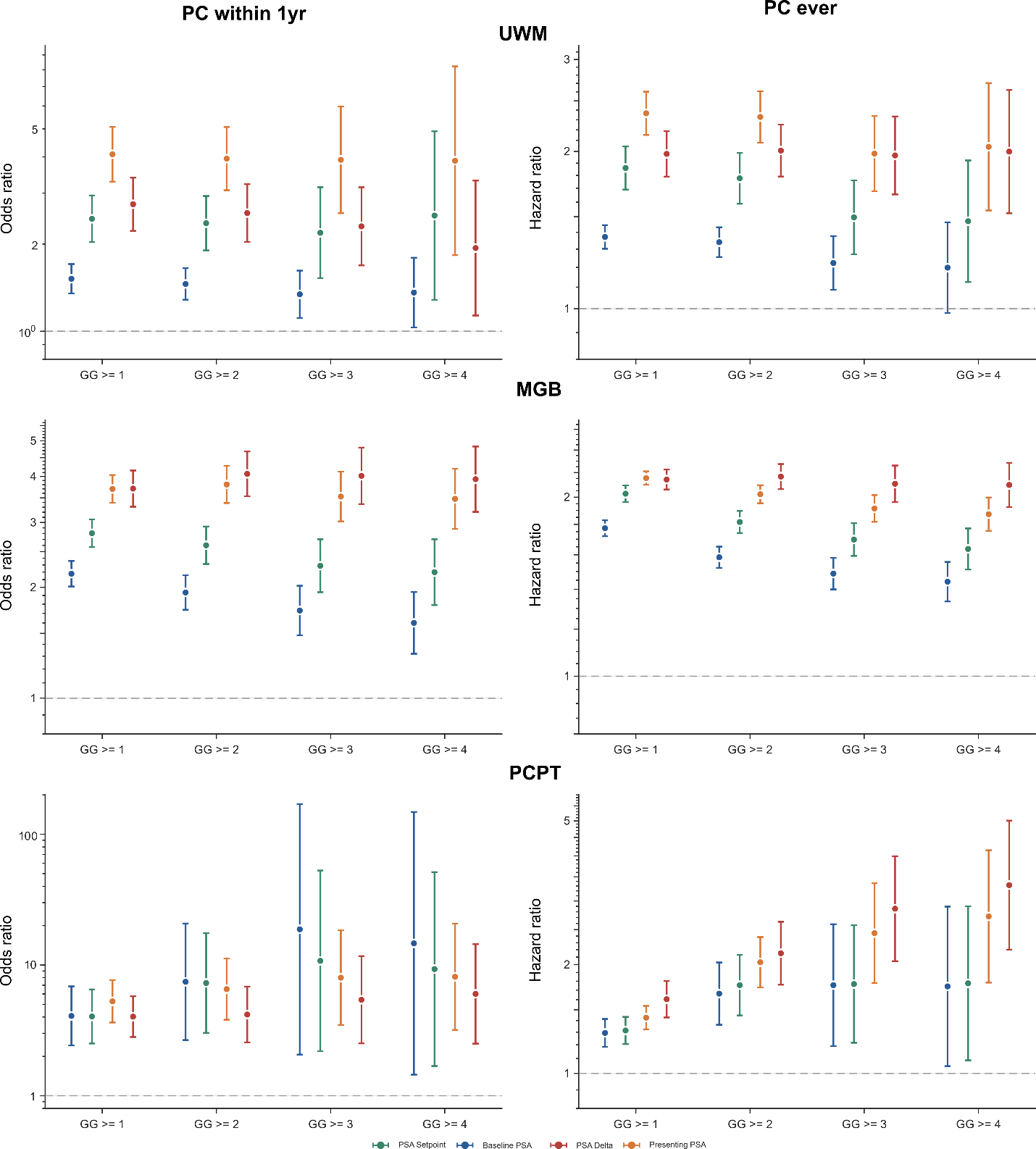

**Supplementary Figure 2 | Odds and hazard ratios for each cohort stratified by Grade Group (GG)**. Each grade refers to any cancers of that severity or greater. Risk was calculated over 1yr (odds ratios) or ever (hazard ratios), using Presenting PSA values between 2-3yrs post setpoint estimation. Note that odds ratios results for Grade Group 4 in the UWM cohort should be interpreted with caution, due to a low event rate (only 10 total cancers of that severity over 1yr).

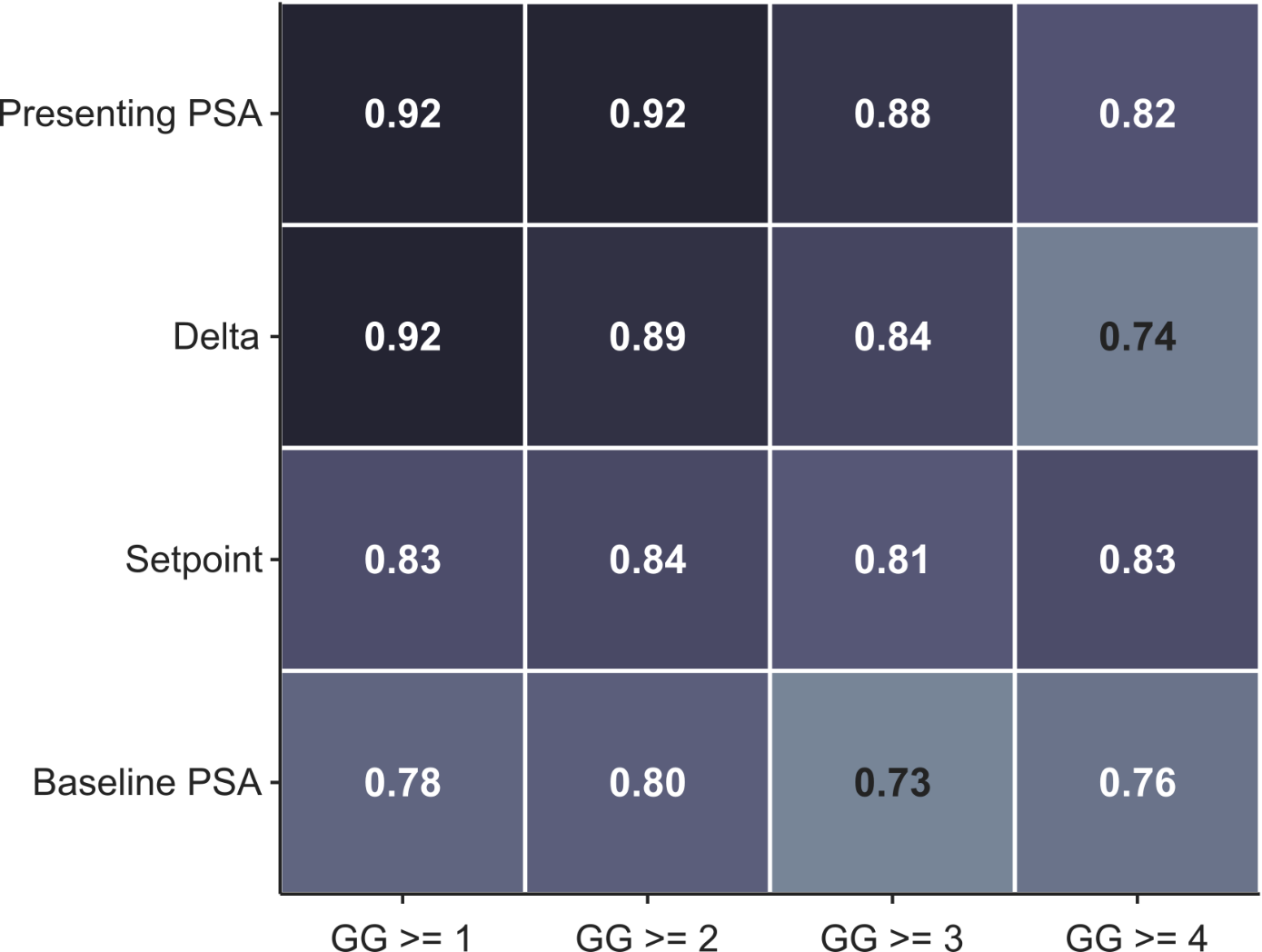

**Supplementary Figure 3 | Predictive performance of each metric by Grade Group.** AUC values in the UWM cohort for univariate prediction of prostate cancer within 1yr. Grade Group refers to all cancers of that severity or higher. Values were calculated using presenting PSA measured 2-3yrs after setpoint estimation. Values for Grade Group 4 should be interpreted with caution, due to a low total event rate (10 events).

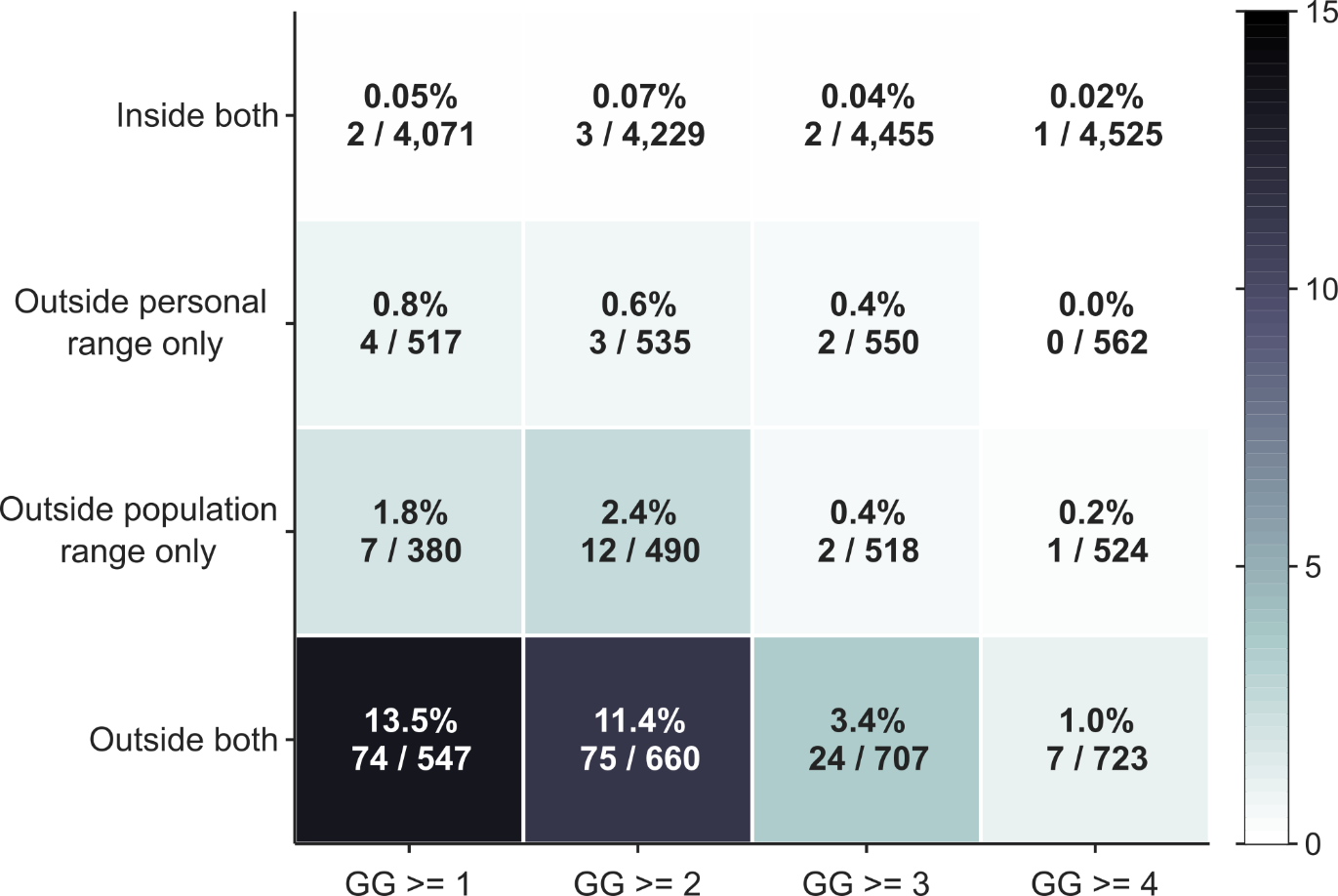

**Supplementary Figure 4 | Prostate cancer risk across Grade Groups stratified by population and personal ranges.** 1yr cancer risk in the UWM cohort is given, stratified by cancer Grade Group and whether the presenting PSA was outside the population or personal range. Grade Group refers to cancer of that severity or higher. Risk was calculated using presenting PSA values measured 2-3yrs post personal range estimation.

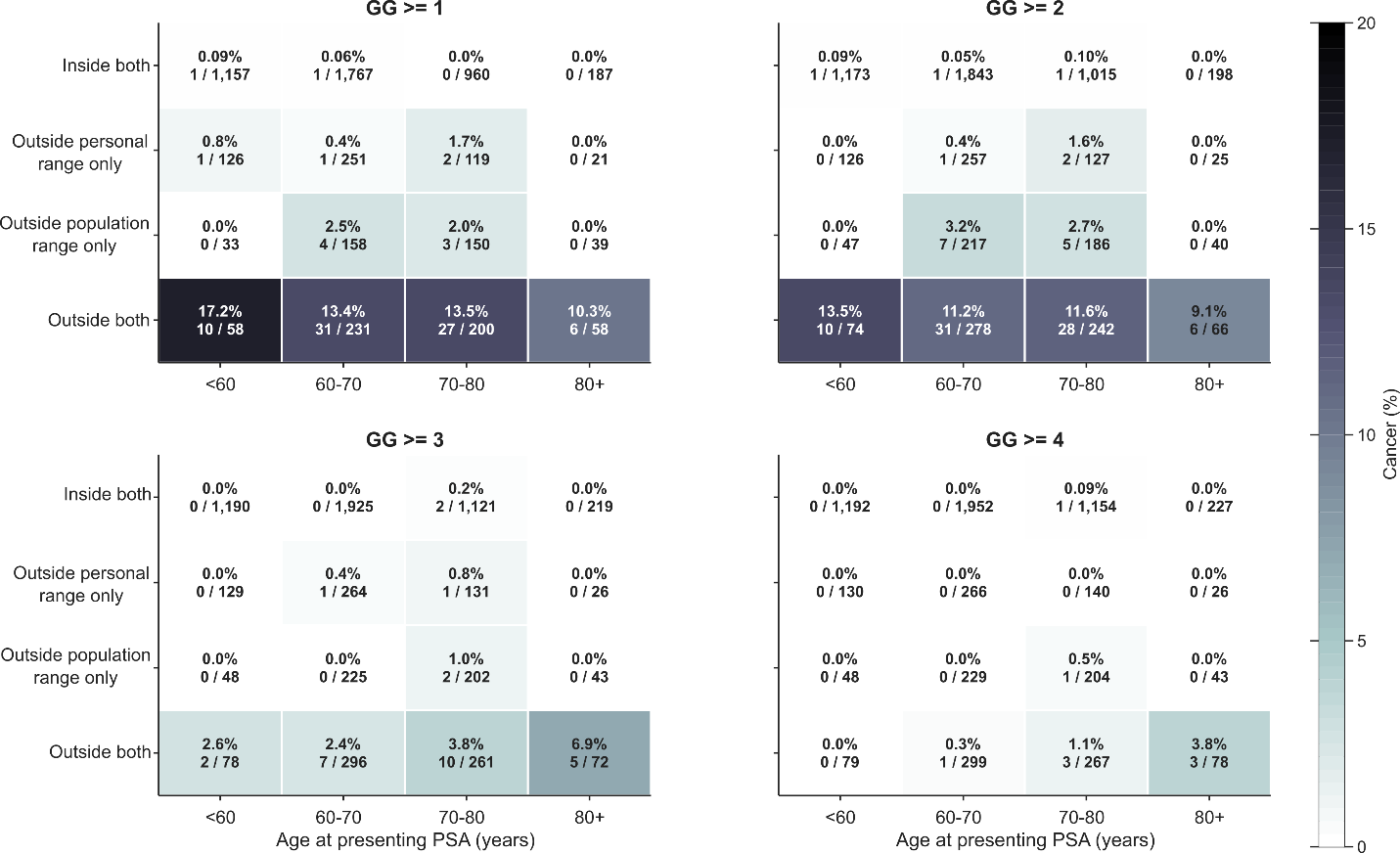

**Supplementary Figure 5 | Prostate cancer risk stratified by population and personal ranges, and by age and Grade Group.** 1yr prostate cancer risk in the UWM cohort is given, stratified by Grade Group, age at presenting PSA, and whether the presenting PSA was outside the population and/or personal ranges. Grade Group refers to any cancer of that severity or higher. Risk was calculated using presenting PSA between 2-3yrs post personal range estimation.

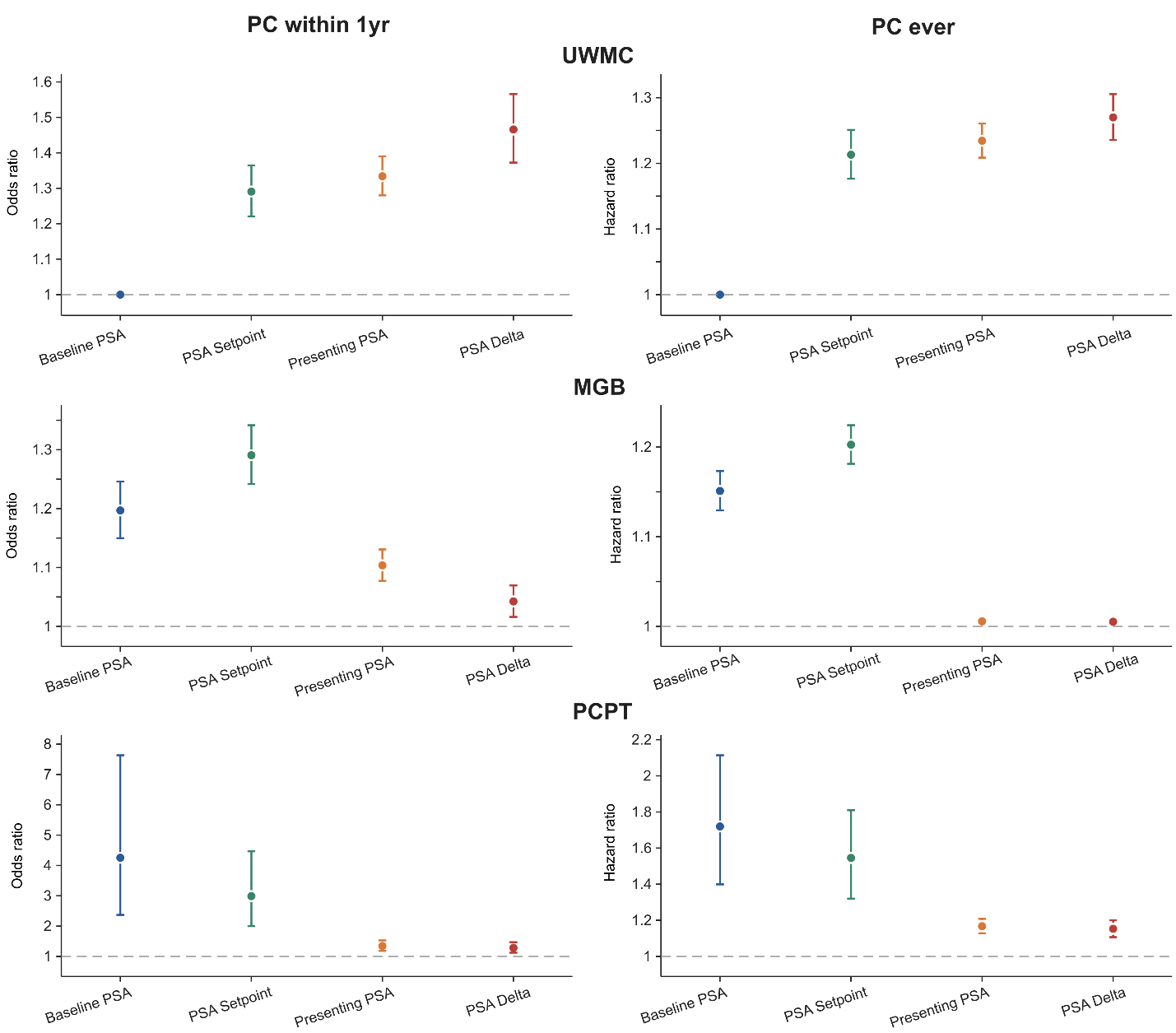

**Supplementary Figure 6 | PC odds and hazard ratios without logarithmic scaling.** Odds and hazard ratios for prostate cancer development (Grade Group 2+) per 1 unit change in each marker, across the three cohorts. Ratios were calculated under the same conditions as in **Fig. 2c**, but without logarithmic scaling. Lack of log scaling leads to extreme inflation and/or deflation of some of the markers, due to the presence of extreme outlier PSA values, inhibiting fair comparisons. PC refers to any diagnosis of prostate cancer with Grade Group of 2 or higher.
